# Childhood Dental Caries and Oral Health Behaviors in a Conflict-Affected Setting: A Cross-Sectional Study Among Children Aged 5–7 Years in Damascus, Syria

**DOI:** 10.64898/2026.12.10.26370194

**Authors:** Abdalla R. Sulaiman, Perwan SH. Khalil, Dima Alrashee

## Abstract

**Background:** Dental caries remains a major public health challenge affecting children worldwide and may contribute to broader health inequalities through its impact on well-being, nutrition, and quality of life. This study examined associations between parental educational attainment, oral health behaviors, dietary habits, and dental caries experience among children aged 5–7 years in Damascus, Syria.

**Methods:** This clinic-based cross-sectional study included 150 children aged 5–7 years recruited from pediatric dental clinics between June 1 and November 1, 2025. Parents completed a structured questionnaire, and children underwent clinical examination using World Health Organization criteria. Primary-dentition caries (dmft) was specified as the primary outcome, whereas permanent-dentition caries (DMFT) was summarized separately. Bivariate analyses and multivariable Poisson regression with robust standard errors were performed.

**Results:** Mean dmft was 3.79 ± 1.89, and 145/150 children (96.7%; 95% confidence interval [CI], 92.4–98.6%) had dmft > 0. Mean DMFT was 0.10 ± 0.36, and 12/150 children (8.0%; 95% CI, 4.6–13.5%) had DMFT > 0. In adjusted analyses (n = 149), toothbrushing no more than once daily (incidence rate ratio [IRR] = 1.38; 95% CI, 1.17–1.64; P < 0.001) and age 7 years versus 5 years (IRR = 1.23; 95% CI, 1.04–1.47; P = 0.018) were associated with higher dmft counts.

**Conclusions:** In this clinic-based sample, childhood dental caries was highly prevalent. Less frequent toothbrushing and older age were independently associated with higher primary-dentition caries counts. These findings support early caregiver-focused oral health promotion and preventive strategies targeting young children. Because of the cross-sectional design and non-probability clinic sampling, the findings should not be interpreted as causal or as population prevalence estimates.

## Introduction

Dental caries remains one of the most prevalent noncommunicable diseases affecting children worldwide and continues to represent a substantial public health challenge despite being largely preventable [1,2]. Untreated dental caries can result in pain, infection, impaired mastication, sleep disturbance, reduced school attendance, and diminished oral health-related quality of life [3,4]. The development of dental caries is multifactorial and reflects interactions among biological, behavioral, environmental, and socioeconomic determinants [5,6]. Frequent exposure to fermentable carbohydrates promotes acid production within dental biofilm and subsequent enamel demineralization, whereas regular plaque removal and adequate fluoride exposure help maintain oral health through remineralization processes [7–9].

Beyond biological mechanisms, childhood oral health is strongly influenced by the broader social determinants of health. Parental educational attainment, health literacy, household resources, and caregiving practices may shape children’s oral hygiene behaviors, dietary patterns, and utilization of preventive dental services [10,11]. Consequently, childhood dental caries is increasingly recognized not only as an oral disease but also as an indicator of social and health inequalities affecting vulnerable populations.

In conflict-affected and resource-constrained settings, barriers to preventive healthcare may further increase the burden of oral diseases among children. Disruptions to healthcare systems, economic hardship, reduced access to preventive services, and limitations in health-promotion activities may adversely affect oral health behaviors and timely utilization of dental care. Oral health therefore represents an important yet often overlooked component of child health and well-being in fragile settings.

In Syria, years of socioeconomic instability have placed considerable pressure on healthcare services and may have limited access to preventive oral healthcare and oral hygiene resources for many families [12]. Previous studies have reported a substantial burden of dental caries among children in Damascus [13–15]. However, evidence exploring behavioral and social determinants of childhood oral health within this context remains limited. In particular, studies examining parental educational characteristics, oral health behaviors, and dietary habits simultaneously among young children are scarce. Understanding these factors may help identify opportunities for targeted preventive interventions and contribute to the development of child-focused oral health promotion strategies in conflict-affected settings. Therefore, this study examined the associations between parental educational characteristics, oral health behaviors, dietary habits, and dental caries experience among children aged 5–7 years attending pediatric dental clinics in Damascus, Syria.

## Methods

### Study Design and Setting

A clinic-based analytical cross-sectional study was conducted between June 1 and November 1, 2025, in pediatric dental clinics in Damascus, Syria. The target population comprised children aged 5–7 years who attended participating clinics accompanied by a parent or legal guardian.

This age range is relevant for monitoring dental caries in the primary dentition and the early eruption of permanent teeth [16].

### Sample Size and Participants

The minimum required sample size was estimated using Cochran’s formula [17], assuming an expected caries prevalence of 90% based on local epidemiological evidence [15], a 95% confidence level (Z = 1.96), and a 5% margin of error. The calculated minimum sample size was 138 participants.

A total of 150 child–parent pairs were recruited using non-probability purposive sampling from clinic attendees who met the eligibility criteria. Inclusion criteria were age between 5 and 7 years and provision of written informed consent by a parent or legal guardian. Children with systemic illnesses, developmental enamel defects, or behavioral conditions preventing reliable clinical examination were excluded. Because recruitment was clinic-based and non-probabilistic, the sample should not be considered representative of all children residing in Damascus.

### Questionnaire and Study Variables

Data were collected using a structured parental questionnaire administered through face-to-face interviews before the clinical examination. The questionnaire collected information on:

1. **Sociodemographic characteristics**, including child age, sex, and maternal and paternal educational attainment (preparatory school or less, secondary school, or university).
2. **Oral health behaviors**, including age at initiation of toothbrushing (≤2 years vs. >2 years), toothbrushing frequency (>1 time/day vs. ≤1 time/day), toothpaste use (yes/no), regular annual dental visits (yes/no), and primary source of oral health information (dentist, school, internet, or television).
3. **Dietary habits**, including frequency of sugary snack and beverage consumption and frequency of acidic or citrus food consumption (>1 time/day vs. ≤1 time/day).

Sugar-consumption frequency was categorized according to the original questionnaire codebook as more than once daily versus once daily or less.

### Questionnaire Validation

Face validity and comprehensibility were assessed in a pilot sample of 25 parents, resulting in minor wording modifications before implementation. Content validity was evaluated by a panel of seven pediatric dentistry experts and demonstrated acceptable Content Validity Ratios (CVR = 0.71–1.00) and Item-Level Content Validity Indices (I-CVI = 0.86–1.00) [18].

Reliability assessment demonstrated good internal consistency (KR-20 = 0.81) and satisfactory two-week test–retest reliability (ICC = 0.87) [19,20]. Exploratory factor analysis yielded a Kaiser–Meyer–Olkin (KMO) value of 0.74 and a significant Bartlett’s test of sphericity (P < 0.001). The resulting two-factor structure (oral hygiene behaviors and dietary habits) accounted for 59.8% of the total variance.

### Clinical Oral Examination

Clinical examinations were performed by a single calibrated dentist under standardized lighting conditions using plane dental mirrors and WHO periodontal probes in accordance with the World Health Organization Oral Health Surveys: Basic Methods [16].

Dental caries experience was recorded separately for primary teeth (dmft) and permanent teeth (DMFT). The primary analytical outcome was the dmft count because primary dentition predominated in this age group. DMFT was reported separately as a secondary descriptive outcome. The two indices were analyzed independently because they represent different dentitions and have distinct clinical and epidemiological interpretations.

### Ethical Considerations

The study protocol was reviewed and approved by the Research Ethics Committee of the Ministry of Health, Syrian Arab Republic (Approval No. 1912/31 (2025)), following scientific review and recommendation by the Center for Strategic Studies and Health Training (CSHT) (Reference No. 440/12, dated 23 April 2025). The study was conducted in accordance with the ethical principles of the Declaration of Helsinki. Written informed consent was obtained from all parents or legal guardians before participation, and all participant data were anonymized prior to analysis.

### Statistical Analysis

Data were analyzed using IBM SPSS Statistics version 26.0 (IBM Corp., Armonk, NY, USA). Descriptive statistics included frequencies, percentages, means, standard deviations (SD), medians, and interquartile ranges (IQR). Primary-dentition (dmft) and permanent-dentition (DMFT) outcomes were summarized separately.

Bivariate comparisons of dmft were performed using Welch independent-samples t tests for binary variables and one-way analysis of variance (ANOVA) for variables with more than two categories. Cohen’s d and eta-squared (η^2^) were reported as measures of effect size.

A multivariable Poisson regression model with a log link and robust (HC0) standard errors was fitted to dmft counts among complete cases (n = 149). Age, toothbrushing frequency, paternal educational level, sugar-consumption frequency, and age at initiation of toothbrushing were entered as categorical predictors. Model fit was evaluated using Pearson chi-square and deviance dispersion statistics. All statistical tests were two-sided, and P values < 0.05 were considered statistically significant.

## Results

A total of 150 children were included in the study, comprising 68 boys (45.3%) and 82 girls (54.7%). The age distribution included 47 children aged 5 years (31.3%), 38 aged 6 years (25.3%), and 65 aged 7 years (43.3%). Regarding parental educational attainment, 32.0% of fathers and 27.3% of mothers held a university degree, 42.0% of fathers and 40.7% of mothers had completed secondary education, and 26.0% of fathers and 32.0% of mothers had preparatory education or less.

Regarding oral health behaviors and dietary characteristics, 61.1% of children consumed sugary snacks or beverages more than once daily, 53.3% brushed their teeth no more than once daily, and 69.3% initiated toothbrushing after 2 years of age. Although 88.7% of children reportedly used toothpaste, 67.3% did not attend regular annual dental check-ups. Dentists (38.7%) and schools (34.7%) were the most frequently reported sources of oral health information, followed by the internet (22.0%) and television (4.7%). Data on sugar-consumption frequency were available for 149 participants, with one observation missing.

The mean dmft score was 3.79 (SD, 1.89), with a median of 4 (IQR, 2–5) and a range of 0–9. Overall, 145 of 150 children (96.7%; 95% CI, 92.4–98.6%) had a dmft score greater than zero. The mean DMFT score was 0.10 (SD, 0.36), with a median of 0 (IQR, 0–0) and a range of 0–2. Twelve children (8.0%; 95% CI, 4.6–13.5%) had a DMFT score greater than zero.

In bivariate analyses (Table 1), higher dmft scores were observed among children who brushed their teeth no more than once daily compared with those who brushed more than once daily (4.44 ± 1.76 vs. 3.06 ± 1.78; P < 0.001; Cohen’s d = 0.78). Higher dmft scores were also observed among children consuming sugary snacks or beverages more than once daily (4.13 ± 1.76 vs. 3.26 ± 2.00; P = 0.008; Cohen’s d = 0.47) and among those who initiated toothbrushing after 2 years of age (4.02 ± 1.88 vs. 3.28 ± 1.83; P = 0.027; Cohen’s d = 0.39).

**Table 1.**
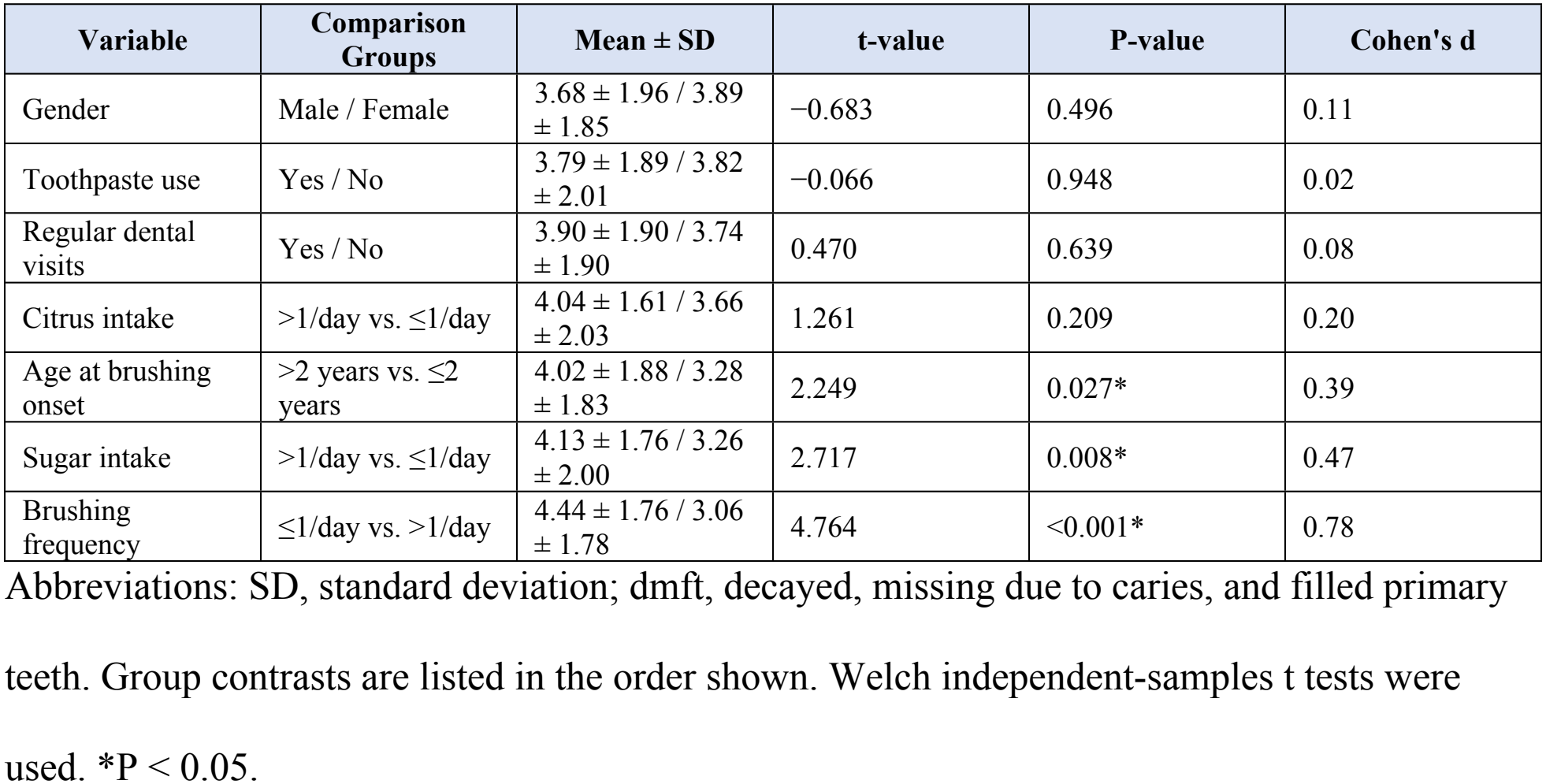
Bivariate comparisons of primary-dentition dmft scores by participant characteristics and behavioral variables (N = 150)

One-way analysis of variance (Table 2) demonstrated significant differences in dmft scores across age groups (F = 6.334, P = 0.002, η^2^ = 0.079), with the highest mean score observed among 7-year-old children (4.38 ± 1.88). Significant differences were also observed according to paternal educational attainment (F = 4.048, P = 0.019, η^2^ = 0.052). No statistically significant differences were identified according to maternal educational attainment (P = 0.121) or source of oral health information (P = 0.104).

**Table 2.** Comparison of primary-dentition dmft scores across participant characteristics (N = 150)

| **Variable** | **Categories** | **Mean ± SD** | **F-value** | **P-value** | **η<sup>2</sup>** |
|---|---|---|---|---|---|
| Child age | 5 years / 6 years / 7 years | 3.49 ± 1.98 / 3.16 ± 1.53 / 4.38 ± 1.88 | 6.334 | 0.002* | 0.079 |
| Paternal education | ≤Preparatory / Secondary / University | 4.26 ± 2.27 / 3.97 ± 1.62 / 3.19 ± 1.78 | 4.048 | 0.019* | 0.052 |
| Maternal education | ≤Preparatory / Secondary / University | 4.21 ± 1.83 / 3.74 ± 1.92 / 3.39 ± 1.87 | 2.139 | 0.121 | 0.028 |
| Advice source | Dentist / Television / Internet / School | 3.98 ± 1.81 / 2.86 ± 2.34 / 4.24 ± 1.92 / 3.42 ± 1.85 | 2.089 | 0.104 | 0.041 |

Abbreviations: SD, standard deviation; ANOVA, analysis of variance; η<sup>2</sup>, eta-squared; Prep, preparatory school; Univ., university degree. \*P < 0.05.

In the multivariable Poisson regression model (n = 149), children who brushed their teeth no more than once daily had a 38% higher expected dmft count than children who brushed more than once daily (IRR = 1.38, 95% CI: 1.17–1.64; P < 0.001). Children aged 7 years had a 23% higher expected dmft count than children aged 5 years (IRR = 1.23, 95% CI: 1.04–1.47; P = 0.018). No significant association was observed for children aged 6 years compared with those aged 5 years (P = 0.614). After adjustment, paternal educational attainment, sugar-consumption frequency, and age at initiation of toothbrushing were not independently associated with dmft counts (Table 3). There was no evidence of substantial Poisson overdispersion (Pearson χ^2^/df = 0.81; deviance/df = 0.90).

**Table 3.** Multivariable Poisson regression model for primary-dentition dmft counts (n = 149)

| **Predictor** | **Comparison** | **IRR** | **95% CI** | **z-value** | **P-value** |
|---|---|---|---|---|---|
| Age | 6 years vs. 5 years | 0.95 | 0.77–1.17 | −0.51 | 0.614 |
| Age | 7 years vs. 5 years | 1.23 | 1.04–1.47 | 2.36 | 0.018* |
| Toothbrushing frequency | ≤1/day vs. >1/day | 1.38 | 1.17–1.64 | 3.82 | <0.001* |
| Paternal education | Secondary vs. preparatory or less | 0.95 | 0.79–1.14 | −0.55 | 0.583 |
| Paternal education | University vs. preparatory or less | 0.86 | 0.69–1.07 | −1.37 | 0.172 |
| Sugar frequency | ≤1/day vs. >1/day | 0.88 | 0.74–1.03 | −1.57 | 0.116 |
| Age at brushing initiation | >2 years vs. ≤2 years | 0.97 | 0.79–1.19 | −0.32 | 0.752 |

IRR, incidence rate ratio; CI, confidence interval. Reference categories: age 5 years; brushing >1 time/day; paternal education preparatory school or less; sugar consumption >1 time/day; brushing initiation ≤2 years. Robust (HC0) standard errors were used. \*P < 0.05.

## Discussion

This clinic-based cross-sectional study examined sociodemographic characteristics, oral health behaviors, and dietary habits associated with dental caries among children aged 5–7 years in Damascus, Syria. Almost all participating children (96.7%) had evidence of caries experience in the primary dentition, whereas permanent-dentition caries was substantially less common. Although these findings should not be interpreted as population prevalence estimates, they highlight a considerable burden of childhood oral disease among children seeking dental care and underscore the public health importance of oral health promotion during early childhood.

Among the factors investigated, toothbrushing frequency showed the strongest and most consistent association with primary-dentition caries. Children who brushed their teeth no more than once daily had significantly higher dmft scores in both unadjusted and adjusted analyses, with a 38% higher expected dmft count in the multivariable model. These findings are consistent with previous studies linking regular toothbrushing practices to lower caries experience among children and reinforce the importance of effective plaque control as a cornerstone of oral disease prevention [21,22]. The observed association is particularly relevant in settings where access to preventive dental services may be limited and where caregiver-supported daily oral hygiene remains one of the most feasible preventive measures.

More frequent sugar consumption was associated with higher dmft scores in the bivariate analyses, consistent with the well-established role of fermentable carbohydrates in the development of dental caries [7–9]. However, this association was no longer statistically significant after adjustment for other factors. This attenuation may reflect confounding, interrelationships among behavioral variables, limited statistical power, or the relatively broad categorization of dietary frequency. While the present findings should not be interpreted as evidence against the importance of dietary sugar, they suggest that dietary behaviors should be considered within a broader behavioral and social context when designing preventive interventions.

Child age was independently associated with higher dmft counts, with the greatest caries burden observed among 7-year-old children. This finding is consistent with the cumulative nature of dental caries, as longer exposure to cariogenic risk factors increases the likelihood of disease occurrence over time. Similar age-related increases in caries experience have been reported among preschool children in other settings [23]. Paternal educational attainment demonstrated a significant association with dmft in unadjusted analyses but did not remain independently associated after adjustment. Although the present study cannot establish causal pathways, these findings are compatible with evidence suggesting that socioeconomic influences on childhood oral health may operate indirectly through behavioral mechanisms such as oral hygiene practices and health-related decision-making.

The absence of a statistically significant association with routine dental attendance should be interpreted cautiously. In many resource-constrained settings, dental visits may occur primarily in response to symptoms rather than as part of routine preventive care. Because reasons for attendance were not measured, it was not possible to distinguish preventive utilization from treatment-seeking behavior. Future studies should further explore the role of healthcare utilization patterns in childhood oral health outcomes.

From a public health perspective, the findings emphasize the importance of early-life oral health promotion and caregiver engagement in preventive strategies. Childhood oral diseases can affect nutrition, school participation, quality of life, and overall well-being, and may contribute to broader health inequalities when preventive resources are not equally accessible. Preventive approaches targeting modifiable behavioral risk factors remain central to efforts aimed at reducing the burden of early childhood caries [24]. These observations are consistent with current global efforts to integrate oral health within broader public health and preventive health strategies [25]. In settings experiencing social and economic constraints, strengthening community- and school-based oral health education initiatives may provide practical opportunities to improve oral health behaviors and reduce preventable disease burden among children.

### Strengths

Strengths of this study include the clinical assessment of caries experience using standardized WHO-based examination procedures, the use of a psychometrically validated parental questionnaire, and the simultaneous evaluation of multiple sociodemographic, behavioral, and dietary determinants of dental caries. These methodological features strengthen the internal validity of the findings and provide a comprehensive assessment of factors associated with dental caries among young children in Damascus.

### Limitations

Several limitations should be considered. First, the cross-sectional design does not establish temporality or causality. Second, purposive recruitment from pediatric dental clinics may have introduced selection bias and limits generalizability to the wider population of children in Damascus. Third, dietary and behavioral information was parent-reported and may be affected by recall and social-desirability bias. Fourth, the number of children with permanent-dentition caries was small, so DMFT was summarized descriptively rather than modeled. Fifth, household income, parental oral health, fluoride exposure, and nutritional indicators were not assessed, leaving scope for residual confounding. Finally, although clinical examinations were performed by a calibrated examiner, a quantitative measure of intra-examiner reliability was not available for reporting.

## Conclusions

Among children aged 5–7 years attending pediatric dental clinics in Damascus, primary-dentition caries experience was highly prevalent. Less frequent toothbrushing and older age were independently associated with higher dmft counts. These findings emphasize the importance of strengthening caregiver-supported oral hygiene practices during early childhood and support the integration of oral health promotion within broader child health and preventive health initiatives. In resource-constrained and conflict-affected settings, accessible community- and school-based preventive strategies may play an important role in reducing the burden of childhood oral diseases. The findings should be interpreted in light of the cross-sectional design, clinic-based purposive sampling, and the limited generalizability of the study population.

## Data Availability

All relevant data underlying the findings of this study are provided within the manuscript and its Supporting Information files (S1 Dataset).

## Acknowledgments

The authors express their sincere gratitude to the staff of the participating pediatric dental clinics in Damascus for their support during data collection and to the children and parents who generously contributed their time and participation to this study.

## Ethics Statement

The study protocol was approved by the Ministry of Health, Syrian Arab Republic (Approval No. 1912/31 (2025)), following review by the Center for Strategic Studies and Health Training (CSHT) (Reference No. 440/12, dated 23 April 2025). All procedures were conducted in accordance with the ethical principles of the Declaration of Helsinki. Written informed consent was obtained from the parent or legal guardian of each participating child before enrollment.

## Competing Interests

The authors declare that they have no competing interests.

## Funding

The authors received no specific funding for this work.

## Data Availability

The de-identified dataset underlying the findings reported in this study is provided as S1 Dataset.

## Notes

### Competing Interest Statement

The authors have declared no competing interest.

### Author Declarations

The study protocol was reviewed and approved by the Research Ethics Committee of the Ministry of Health, Syrian Arab Republic (Approval No. 1912/31 (2025)), following scientific review and recommendation by the Center for Strategic Studies and Health Training (CSHT) (Reference No. 440/12, dated 23 April 2025).

